# Process- and Embodiment-Focused Psychology (PEP) for Depression: A Pragmatic Multicenter Waitlist-Controlled Pilot Trial

**DOI:** 10.64898/2026.12.21.26371116

**Authors:** Antonia Pfeiffer, Laura Grabener, Beverly Jahn, Can Kulens, Alisia Reimann, Samantha Jacobs, Michael Bohne, Florian Beissner

## Abstract

**Background:** Major depressive disorder is a prevalent and disabling condition for which effective and scalable psychotherapeutic interventions are needed. Process- and Embodiment-Focused Psychology (PEP) is a brief manualized intervention integrating cognitive restructuring with sensorimotor self-stimulation techniques. The present study evaluated the preliminary effectiveness of PEP for depressive symptoms in a real-world outpatient setting.

**Methods:** In a pragmatic waitlist-controlled pilot study, 52 adults with moderate depressive symptoms were allocated to an immediate treatment group (n = 22) or a waitlist control group (n = 30). Depressive symptom severity was assessed using the Beck Depression Inventory-II (BDI-II). Secondary outcomes included sense of coherence (SOC), self-esteem, self-efficacy, anxiety, and life satisfaction. Outcomes were analyzed using linear mixed-effects models with repeated measures. The waitlist group subsequently received the intervention, allowing an additional within-group replication of treatment effects.

**Results:** Modified intention-to-treat analyses revealed a significant group-by-time interaction for depressive symptoms (F(1,47.1) = 28.59, p < .001). The intervention produced a large within-group effect (d = 1.71) and a substantial difference-in-differences effect (d = 1.23). Secondary analyses showed significant improvements in SOC, self-esteem, and self-efficacy in the treatment group relative to the waitlist control. Anxiety and life satisfaction did not show significant interaction effects. After the waiting period, the control group demonstrated comparable symptom reductions following the intervention. Treatment gains remained stable at six-month follow-up. Exploratory analyses suggested similar outcomes across therapists with different professional licensure backgrounds.

**Conclusion:** This pragmatic pilot study provides preliminary evidence that PEP may represent a promising brief intervention for depressive symptoms. The large effect sizes and replicated symptom reductions across treatment phases warrant further investigation in fully randomized controlled trials with larger samples and rigorous diagnostic procedures.

**Clinical Trial Registration:** German Clinical Trials Register (DRKS), https://drks.de/search/en/trial/DRKS00033846, identifier DRKS00033846. The trial was retrospectively registered on 19 April 2024, 18 days after enrolment of the first participant began on 1 April 2024.

## 1 Introduction

Major Depressive Disorder (MDD) is a disabling psychiatric disorder involving dysregulation across multiple affective, cognitive, and neurophysiological systems (Drevets et al., 2008; Otte et al., 2016). A moderate depressive episode is characterized by persistent low mood, loss of interest and pleasure, reduced motivation and pronounced fatigue on most days for at least 14 days. Furthermore, reduced self-esteem and self-confidence are frequently reported, as well as additional symptoms such as sleep disturbances and reduced appetite. The ability to cope with everyday life is significantly impaired, to the point of incapacity for work (World Health Organization, 2015).

In recent years the prevalence of depression has increased steadily, lifetime prevalence has reached 20% worldwide (GBD 2019 Mental Disorders Collaborators, 2022). The long-term course of depression is characterized as highly recurrent, often leading to significant costs for both patients and society. The WHO assumes that by the year 2030 depression will represent the highest global burden.

Consistent with this, recent Global Burden of Disease data indicate that depressive disorders already represent the largest single contributor to the global burden of mental disorders, accounting for 37.3% of all mental disorder disability-adjusted life years (DALYs) and ranking as the second leading cause of years lived with disability (YLDs) across all disorders worldwide (World Health Organization, 2011; GBD 2019 Mental Disorders Collaborators, 2022; Chen et al., 2025).

First-line treatment for MDD typically consists of either cognitive behavioral therapy (CBT) or pharmacotherapy (Qaseem et al., 2023). While both approaches have demonstrated efficacy in reducing acute depressive symptoms (Cuijpers et al., 2023), effect sizes are generally modest to moderate and sustained remission remains challenging, as relapse and recurrence are common (Cuijpers et al., 2021; Velten et al., 2025).

Moreover, the need for psychotherapeutic treatment, particularly for depression, substantially exceeds available provision. In Germany, this gap is most particularly evident in persistently long waiting times. Despite the reform of the psychotherapy guidelines in 2017, patients wait an average of approximately 12.5 weeks for an initial consultation and 23 to 24 weeks before regular psychotherapy commences (Grünzig et al., 2018; BPtK, 2022; Wiegand et al., 2025) - a structural bottleneck with direct clinical consequences for a disorder whose course is highly sensitive to treatment delay. At the same time, many patients with depressive symptoms are initially managed in primary care settings, underscoring the need to integrate brief psychological interventions at this level to reduce treatment gaps (Cobos-Campos et al., 2025).

Process- and Embodiment-focused Psychology (PEP) is an integrative psychotherapeutic approach combining cognitive techniques with structured sensorimotor interventions. Core components of the approach include acupoint tapping, circular rubbing self-stimulation, embodiment-focused gestures, and eye movements, as well as the Cognitive Coherence Test, structured self-esteem training, and continuous monitoring of embodiment markers such as posture, facial expression, breathing, and voice. PEP treatment for depression is delivered in a manual-guided format and is characterized by a therapeutic stance emphasizing ease, confidence, and gently attuned humor.

Since 2009, several thousand practitioners have been trained in PEP, the majority in German speaking countries. Notably, PEP is a psychotherapeutic approach that, in addition to its use by psychotherapists can be applied by general practicioners and other healthcare providers. PEP may therefore be well suited to help address gaps in mental healthcare provision. An accumulation of clinical evidence for effectiveness in depression, and initial scientific evidence from a preliminary study (Grabener et al., 2026) has led to this pilot study. Furthermore, evidence from two fMRI studies has provided initial indications of a mechanism of action (Wittfoth et al., 2020, 2022).

Therapists in the present study followed a structured treatment manual. The pragmatic pilot trial presented here therefore aimed to evaluate the preliminary effectiveness and feasibility of PEP for moderate depressive symptoms in a real-world outpatient setting, while exploring its potential effects on self-related psychological constructs.

## 2 Materials and Methods

### 2.1 Study design

This study was conducted as an interventional, multicenter, parallel-group, open-label pilot trial with a waitlist control condition evaluating PEP for the treatment of moderate depressive episodes (ICD-10 F32.1; World Health Organization, 2015). The trial was retrospectively registered in the German Clinical Trials Register (DRKS00033846; see Trial registration).

The PEP intervention was manual-guided and comprised 12 treatment sessions, corresponding to half the duration of a standard short-term psychotherapy in Germany (typically 24 sessions). Assessments were conducted at baseline (T1) and after the initial study phase (T2). During the initial study phase, participants in the experimental group (EG) received the PEP intervention, whereas participants in the waitlist control group (WL) received no treatment. After completion of the EG’s treatment phase, participants in the WL received the same intervention, followed by a post-treatment assessment conducted exclusively in the WL (T3). Six months after treatment completion, a follow-up assessment was administered to all participants (T4).

The primary endpoint was differential change in depressive symptom severity between groups during the initial study phase (T1–T2). The primary analysis tested the group × time interaction.

Group allocation was based on therapist availability and geographic proximity (practice location and participant residence) rather than on centralized randomization. Consequently, the study does not constitute a fully randomized controlled trial but reflects a pragmatic allocation design embedded in real-world service structures.

Therapists delivering the intervention differed between study arms: participants in the EG were treated by therapists belonging to professional group 1 (see below), whereas participants in the WL received the intervention after the waiting period from therapists belonging to professional group 2. All therapists delivered the manual-guided PEP intervention.

Prior to study initiation, therapists received structured briefing on diagnostic criteria and study procedures and were provided with supporting assessment materials, including guidance on the evaluation of suicidality.

### 2.2 Trial registration

The trial was registered in the German Clinical Trials Register (DRKS00033846) on April 19, 2024. Enrolment of the first participant began on April 1, 2024; registration was therefore completed 18 days after the start of enrolment and is recorded as retrospective. Registration was prepared in parallel with the ethics submission and was completed during the initial enrolment phase, before any outcome data had been analysed.

All outcome measures reported here were pre-specified prior to enrolment in the study protocol approved by the Ethics Committee of the State Medical Association of Lower Saxony on March 8, 2024 (application submitted February 23, 2024). The registry entry specifies the same primary endpoint (reduction in BDI-II score), the same secondary constructs, the same crossover treatment of the waitlist group, and the same six-month follow-up as reported in this manuscript. The planned sample size (n = 50) and the achieved sample size (n = 52) likewise correspond to the registered figures. No endpoints were added, removed, or redefined after the start of the trial, and no interim analyses were conducted prior to registration. The full registration record, including its version history, is publicly accessible.

The DRKS registry provides only a binary classification of allocation (randomized vs. non-randomized) and does not accommodate the partially randomized design used here (see Study design). The initial registry entry recorded the allocation as non-randomized; following guidance from the DRKS data management team, the entry was subsequently reclassified as randomized to fit the available registry categories. This change is documented in the public version history of the record. The trial is reported throughout this manuscript according to the allocation procedure actually implemented, rather than according to the registry’s binary label.

### 2.3 Participants

Participants were adults (≥ 18 years in Germany) recruited from outpatient practice settings. There was no upper age limit. Participants of all sexes/genders were eligible.

Participants were included if they presented with symptoms of a moderate depressive episode and were willing to participate in the study following informed consent. The inclusion decision was based on clinical judgement by the treating therapists regarding the presence of a moderate depressive episode (ICD-10 F32.1; World Health Organization, 2015). A baseline BDI-II score ≥ 20 was additionally applied as an orienting threshold, corresponding to at least moderate depressive symptom severity according to the German S3 guideline / National Care Guideline (NVL) for Unipolar Depression (Härter et al., 2010).

Where scores deviated from this threshold, the inclusion decision was made jointly by the study coordinator and the respective therapist following completion of the clinical intake assessment; the determining criterion was the therapist’s overall judgement that symptom severity corresponded to a moderate depressive episode and that participation in the intervention was clinically appropriate.

Exclusion criteria were:

- Current psychotherapy, coaching, treatment by a non-medical practitioner, or neurofeedback intervention
- Diagnosis of a psychotic disorder
- Diagnosis of bipolar disorder
- Diagnosis of a personality disorder
- Concurrent participation in another clinical trial
- Retirement application, ongoing application for reduced earning capacity pension, or ongoing social court proceedings

The originally planned sample size was 50 participants; 52 were ultimately enrolled.

### 2.4 Therapeutic intervention

PEP is a new integrative psychotherapeutic approach (Bohne, 2021; Wittfoth et al., 2022; Bohne, 2024). It incorporates three central intervention components: tapping-based sensorimotor self-stimulation, the Cognitive Coherence Test, and structured self-esteem training. It combines different psychotherapeutic methods and integrates neuroscientific findings on affective–physiological dynamics. PEP integrates structured cognitive refraiming with targeted sensorimotor interventions including acupoint tapping, circular rubbing self-stimulation, embodiment gestures and eye movements. This simultaneously engages top-down cognitive processes and bottom-up regulatory pathways, with the goal to address all components of affective distress.

A central element of PEP is the detailed monitoring of the patient’s embodiment. Embodiment refers to the bidirectional interplay between cognitive processes and bodily states as expressed in posture, facial expression, breathing patterns, and vocal prosody. During the session, these signs serve as process indicators, enabling the identification and targeted activation of maladaptive depressive schemas. Core symptoms experienced in everyday life are deliberately elicited within the immediate therapeutic context. Acute affective arousal is then regulated in real time through targeted sensorimotor self-stimulation, particularly acupoint tapping. In addition, standardized therapeutic procedures are used to identify dysfunctional cognitions, unconscious self-critical patterns, and implicit relational dynamics. Dysfunctional self-concepts are made explicit, emotionally activated, and restructured through adaptive beliefs, which are then consolidated via simultaneous sensorimotor self-stimulation. An attitude of ease, confidence, and gently attuned humor on the part of the therapist is a core feature of PEP. Particularly the humor- and ease-related dimensions of the therapeutic stance have been associated with reduced depressive symptoms and with increases in optimism, resilience, and positive affect (Siviy and Panksepp, 2011; Proyer et al., 2021; Shen and Crawley, 2025). Taken together, PEP may be conceptualized as an integrative short-term intervention that targets maladaptive depressive schemas through the convergence of embodied activation, cognitive restructuring, and sensorimotor self-stimulation, embedded within a relational therapeutic context characterized by ease and humor.

### 2.5 Therapists

Therapists were distributed across Germany and represented two professional groups reflecting different levels of formal psychotherapy licensure.

Group 1 consisted of fully licensed psychotherapists and physicians with completed specialist training in psychiatry, psychotherapy or psychosomatic medicine. All practitioners in this group were authorized to provide psychotherapy within the German statutory health care system.

Group 2 included general practitioners and other physicians without formal psychotherapy specialization, as well as non-medical practitioners licensed to provide complementary or alternative therapeutic services.

All therapists, regardless of professional background, had completed formal training in PEP. Inclusion as a study therapist required completion of the basic PEP training as well as at least two additional advanced PEP training workshops. Prior to study initiation, therapists received a study-specific briefing on the manualized intervention protocol and participated in regular supervision sessions at two-week intervals throughout the study period to support treatment adherence and competence.

During the initial study phase, participants in the EG group were treated by licensed psychotherapy providers (Group 1), whereas participants in the WL were treated by practitioners from the second therapist group (Group 2). This design allowed two complementary comparisons: first, a controlled comparison of PEP versus a waiting condition (EG vs. WL during T1–T2), and second, an exploratory examination of treatment outcomes when the intervention was delivered by practitioners without formal psychotherapy licensure after the waitlist phase (T2–T3). Because therapist background and study group were structurally linked during the initial phase, comparisons between therapist groups should be interpreted as exploratory.

### 2.6 Outcomes

Depressive symptom severity was assessed using the Beck Depression Inventory-II (BDI-II), a widely used self-report questionnaire consisting of 21 items rated on a four-point scale reflecting symptom severity over the past two weeks (Beck et al., 1996). The validated German version was used (Hautzinger et al., 2006). Total scores range from 0 to 63, with higher scores indicating greater depressive symptom severity.

Secondary outcomes included anxiety symptoms, sense of coherence (SOC), self-efficacy, self-esteem, and life satisfaction. Anxiety symptoms were measured using the Beck Anxiety Inventory (BAI), a 21-item self-report instrument assessing the severity of anxiety symptoms during the past week (Beck et al., 1988). The German adaptation by Margraf and Ehlers (2007) was used.

SOC was assessed with Antonovsky’s Sense of Coherence Scale, a 29-item questionnaire measuring the dimensions of comprehensibility, manageability, and meaningfulness (Antonovsky, 1987). The German validated version described by Schumacher et al. (2000) was used.

Self-efficacy was assessed using the German Generalized Self-Efficacy Expectancy Scale (GSWE) developed by Von Collani and Schyns (1999), a German adaptation of the generalized self-efficacy construct originally proposed by Schwarzer and Jerusalem (1995).

Self-esteem was measured with the Rosenberg Self-Esteem Scale (RSES), a widely used 10-item instrument assessing global self-worth (Rosenberg, 1965). The revised German version by Von Collani and Herzberg (2003) was employed.

Life satisfaction was assessed using the single-item Life Satisfaction scale (L-1) developed by Beierlein et al. (2015). The scale consists of one item rated on an eleven-point response scale ranging from 0 to 10.

All instruments are validated self-report measures widely used in clinical and psychological research. Higher scores indicate greater symptom severity or higher levels of the respective construct.

### 2.7 Ethical Approval

The study was approved by the Ethics Committee of the State Medical Association of Lower Saxony (approval date March 8, 2024), with additional approvals obtained from the Ethics Committee Westfalen-Lippe (April 12, 2024) and the Ethics Committee of the State Medical Association of Hessen (April 17, 2024). All participants provided written informed consent prior to participation.

### 2.8 Data analysis

All computations and data manipulations were performed using custom scripts written in Python 3.10.12 (NumPy, pandas, Matplotlib, Seaborn). Statistical analyses were conducted in jamovi 2.7.13 (The jamovi project, 2024) and complemented by custom Python scripts. Descriptive statistics are reported as mean ± SD for normally distributed variables and median [IQR] for non-normally distributed variables. All statistical tests were two-tailed with a significance level of α = 0.05.

ChatGPT (OpenAI; various models, accessed August 2024 to February 2026) was used to support the development and refinement of the custom Python scripts. All AI-assisted code and the resulting outputs were reviewed and checked by the authors before being used in the analyses and manuscript.

ChatGPT was also used during manuscript preparation to support language editing and structural refinement. All analytical decisions, interpretation of the findings, and final manuscript content remained the responsibility of the authors.

As the primary outcome was change in depressive symptom severity during the initial study phase (T1–T2), treatment effects were analyzed using linear mixed-effects models with time (T1 vs. T2) as a repeated factor and group (EG vs. WL) as a between-subject factor, including subject-specific random intercepts. The time × group interaction was considered the primary test of treatment efficacy. Sensitivity analyses included sex as an additional fixed effect.

Secondary outcomes were analyzed using linear mixed-effects models with the same factor structure (time × group). When significant effects were observed, post hoc pairwise comparisons were conducted using paired or independent-samples t-tests as appropriate, with Bonferroni correction for multiple comparisons.

Standardized effect sizes were calculated to facilitate interpretation of treatment effects. Between-group effect sizes at post-treatment were expressed as Cohen’s d based on pooled standard deviations, and within-group effect sizes were calculated for pre–post changes within the EG.

Follow-up and crossover analyses were conducted using linear mixed-effects models restricted to the respective subgroup. Missing data were not imputed; analyses were based on available cases. Both modified intention-to-treat (mITT) and per-protocol (PP) analyses were performed. Given the pilot nature of the study, emphasis was placed on effect size estimation and consistency of effects rather than sole reliance on statistical significance.

## 3 Results

### 3.1 Sample and participant flow

A total of 52 participants were enrolled in the study, including 22 in the EG and 30 in the WL (**Figure 1**). All participants completed the baseline assessment (T1) and were included in the mITT analyses.

**Figure 1.**
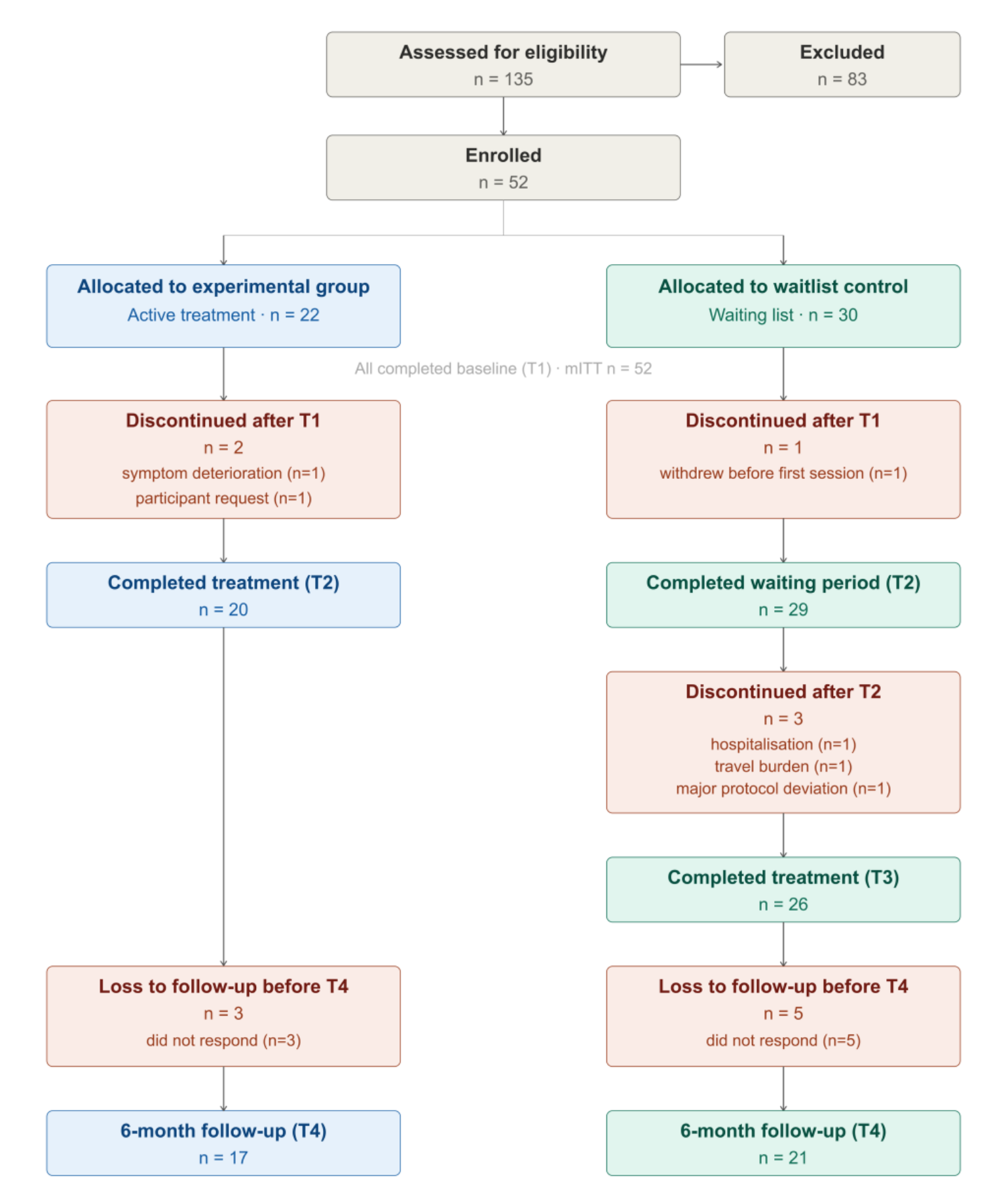
Participant flow diagram. CONSORT flow diagram illustrating participant flow from eligibility screening through enrolment, treatment, and follow-up assessment in the experimental group and waitlist control group.

### 3.2 Baseline characteristics

Baseline characteristics are summarized in **Table 1**. The EG had a median age of 46.5 years (IQR 36.5–52) and the WL 52.5 years (IQR 34.8–57); age distributions did not differ significantly between groups (U = 275, p = .308).

**Table 1.**
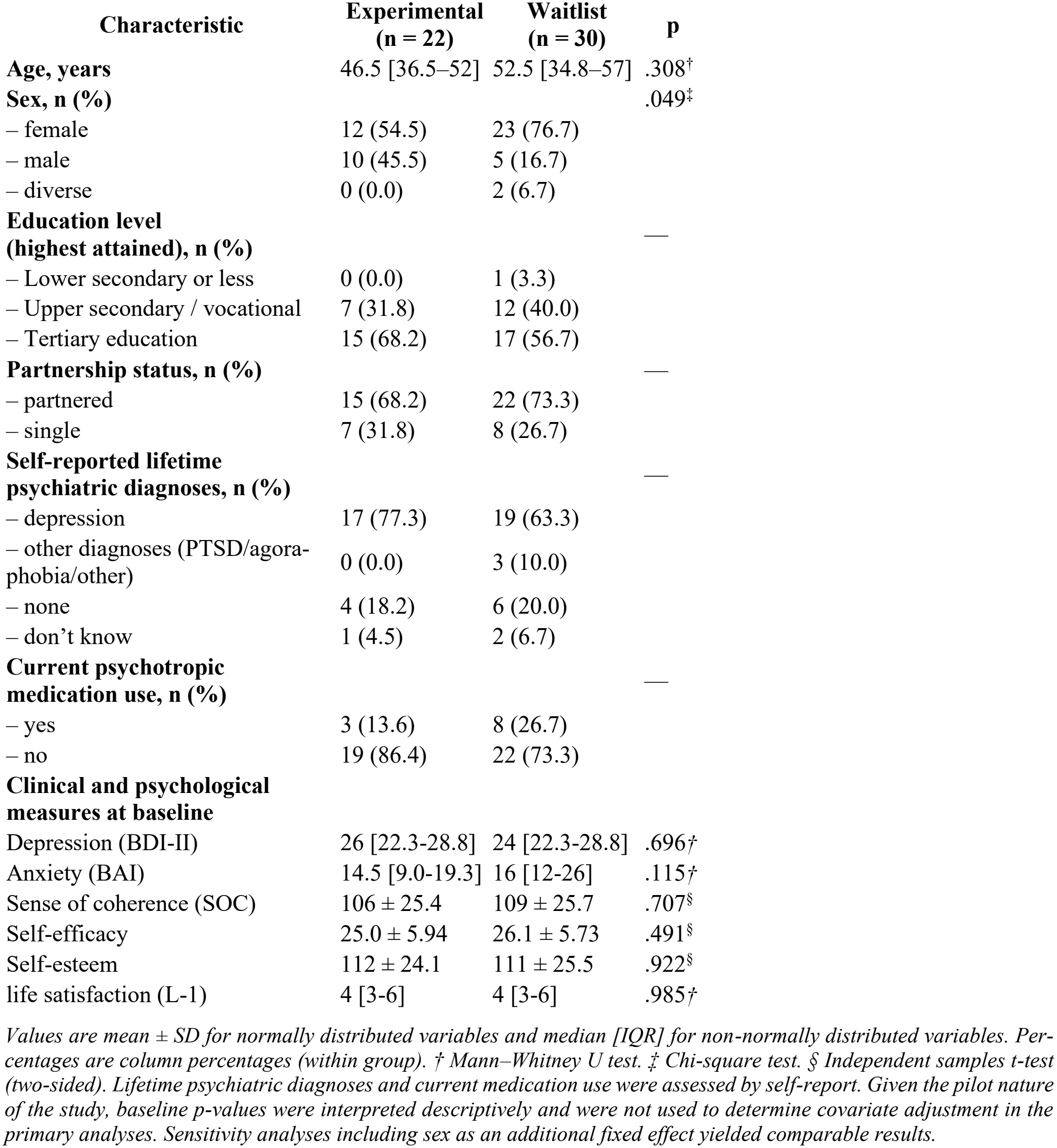
Baseline characteristics.

| **Characteristic** | **Experimental<br>(n = 22)** | **Waitlist<br>(n = 30)** | **p** |
|---|---|---|---|
| **Age, years** | 46.5 [36.5–52] | 52.5 [34.8–57] | .308<sup>†</sup> |
| **Sex, n (%)** |  |  | .049<sup>‡</sup> |
| – female | 12 (54.5) | 23 (76.7) |  |
| – male | 10 (45.5) | 5 (16.7) |  |
| – diverse | 0 (0.0) | 2 (6.7) |  |
| **Education level<br>(highest attained), n (%)** |  |  | — |
| – Lower secondary or less | 0 (0.0) | 1 (3.3) |  |
| – Upper secondary / vocational | 7 (31.8) | 12 (40.0) |  |
| – Tertiary education | 15 (68.2) | 17 (56.7) |  |
| **Partnership status, n (%)** |  |  | — |
| – partnered | 15 (68.2) | 22 (73.3) |  |
| – single | 7 (31.8) | 8 (26.7) |  |
| **Self-reported lifetime psychiatric diagnoses, n (%)** |  |  | — |
| – depression | 17 (77.3) | 19 (63.3) |  |
| – other diagnoses (PTSD/agora-phobia/other) | 0 (0.0) | 3 (10.0) |  |
| – none | 4 (18.2) | 6 (20.0) |  |
| – don’t know | 1 (4.5) | 2 (6.7) |  |
| **Current psychotropic medication use, n (%)** |  |  | — |
| – yes | 3 (13.6) | 8 (26.7) |  |
| – no | 19 (86.4) | 22 (73.3) |  |
| **Clinical and psychological measures at baseline** |  |  |  |
| Depression (BDI-II) | 26 [22.3-28.8] | 24 [22.3-28.8] | .696*†* |
| Anxiety (BAI) | 14.5 [9.0-19.3] | 16 [12-26] | .115*†* |
| Sense of coherence (SOC) | 106 ± 25.4 | 109 ± 25.7 | .707<sup>§</sup> |
| Self-efficacy | 25.0 ± 5.94 | 26.1 ± 5.73 | .491<sup>§</sup> |
| Self-esteem | 112 ± 24.1 | 111 ± 25.5 | .922<sup>§</sup> |
| life satisfaction (L-1) | 4 [3-6] | 4 [3-6] | .985*†* |

*Values are mean ± SD for normally distributed variables and median [IQR] for non-normally distributed variables. Percentages are column percentages (within group). † Mann–Whitney U test. ‡ Chi-square test. § Independent samples t-test (two-sided). Lifetime psychiatric diagnoses and current medication use were assessed by self-report. Given the pilot nature of the study, baseline p-values were interpreted descriptively and were not used to determine covariate adjustment in the primary analyses. Sensitivity analyses including sex as an additional fixed effect yielded comparable results.*

Consistent with our primary inclusion criterion of a moderate depressive episode as established by clinical judgement, the majority of participants met the conventional BDI-II threshold for moderate depression (≥ 20) at baseline: 19 of 22 participants in the EG and 24 of 30 in the WL.

Sex distribution differed between groups, with a higher proportion of female participants in the WL (χ²(2, N = 52) = 6.04, p = .049). Educational attainment was high in both groups, with the majority reporting tertiary education. Partnership status and self-reported comorbid diagnoses were broadly comparable across groups. Use of psychotropic medication at baseline was reported by 13.6% of participants in the EG and 26.7% in the WL.

Independent-samples tests revealed no significant baseline differences between groups for primary or secondary outcome measures, including depressive symptom severity (BDI-II; Mann–Whitney U test: U = 309, p = .696). Sex was the only baseline characteristic differing between groups. Sensitivity analyses including sex as an additional fixed effect did not materially alter the results.

### 3.3 Attrition and missing data

Three participants discontinued after baseline (EG: 2; WL: 1). In the EG, reasons for discontinuation were symptom deterioration (n = 1) and participant request in favour of day-clinic treatment (n = 1). The waitlist participant withdrew prior to the first session. An additional three participants in the WL discontinued after T2, due to hospitalisation (n = 1), travel burden (n = 1), and a major protocol deviation (n = 1). Loss to follow-up occurred in eight participants (EG: 3; WL: 5), all of whom did not respond to follow-up contact after completing their respective post-treatment assessment.

All 52 participants were included in the mITT analyses using linear mixed-effects models with all available data. PP analyses excluded participants who discontinued before the post-treatment assessment or exhibited major protocol violations.

### 3.4 Primary outcome: depressive symptom severity (BDI-II)

#### 3.4.1 Modified Intention-to-Treat (mITT)

All 52 enrolled participants were included in the mITT analyses using linear mixed-effects models with subject-specific random intercepts. A significant group × time interaction emerged for depressive symptoms, F(1, 47.1) = 28.59, p < .001, indicating that the reduction in depressive symptoms differed significantly between groups (**Figure 2**, **Table 2**).

**Figure 2.**
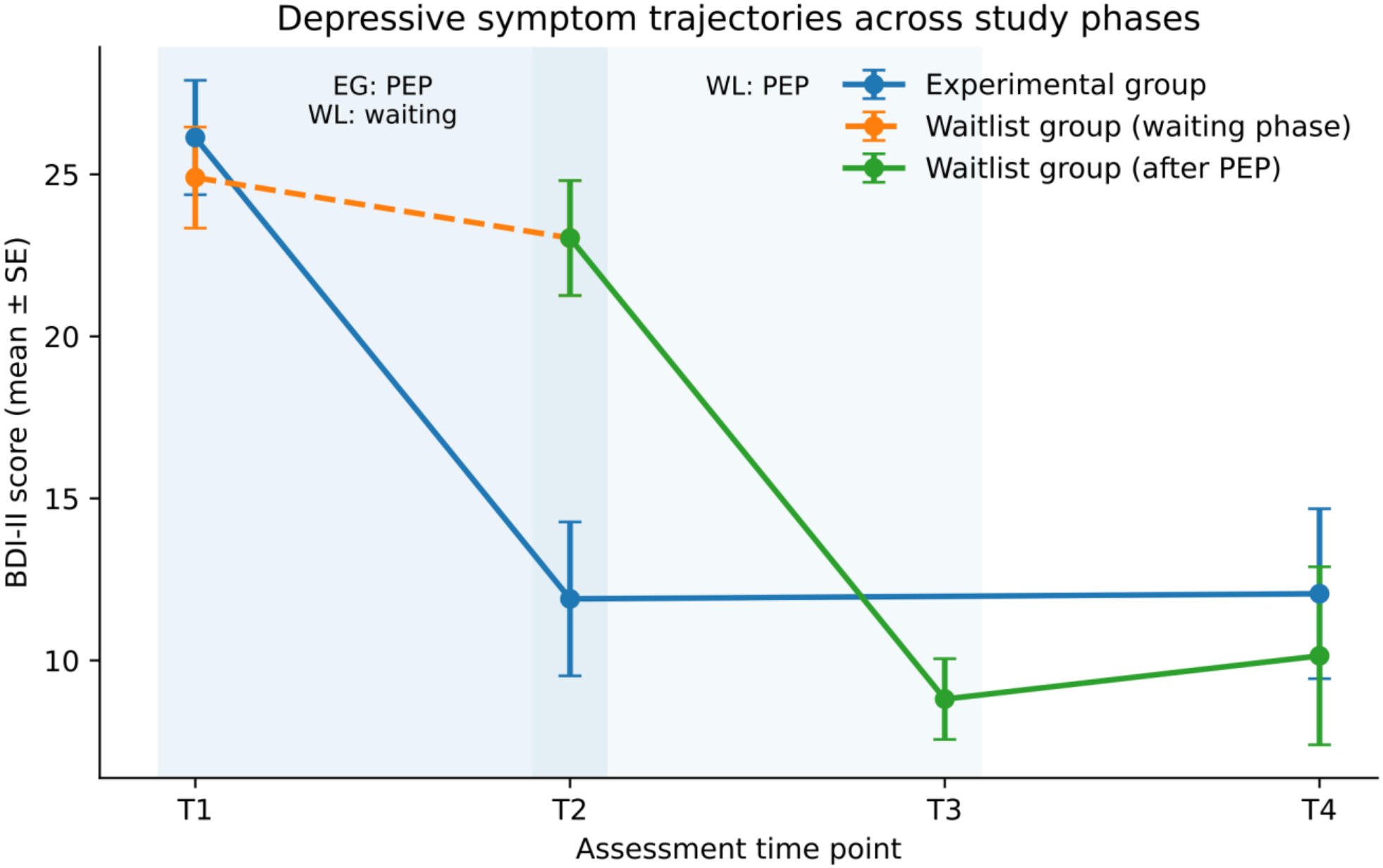
Depressive symptom trajectories across study phases. Mean depressive symptom severity (BDI-II scores ± standard error of the mean) across assessment time points. During the initial study phase (T1–T2), participants in the experimental group received the PEP intervention whereas the waitlist control group received no treatment. After completion of the experimental group’s treatment phase, participants in the waitlist group received the same intervention (T2–T3). Follow-up assessments (T4) were conducted six months after treatment completion. The experimental group was not assessed at T3.

**Table 2.** Linear mixed-effects model for depressive symptom severity (BDI-II)

| **Effect** | **Estimate** | **SE** | **95% CI** | **t** | **p** |
|---|---|---|---|---|---|
| Intercept | 21.72 | 1.20 | 19.34 – 24.11 | 18.09 | <.001 |
| Group (WL vs EG) | 4.54 | 2.40 | −0.23 – 9.31 | 1.89 | .065 |
| Time (T2 vs T1) | −7.59 | 1.08 | −9.74 – −5.45 | −7.03 | <.001 |
| Group × Time | **11.55** | 2.16 | 7.26 – 15.84 | 5.35 | **<.001** |

*Linear mixed-effects model with subject-specific random intercepts. Marginal R<sup>2</sup> = 0.215. Conditional R<sup>2</sup> = 0.746. Number of participants = 52. Number of observations = 101*

Post hoc comparisons indicated that the EG (PEP) showed a substantial reduction in BDI-II scores from T1 to T2 (Δ = −13.37, p < .001), whereas the WL did not show a significant change (Δ = −1.82, p = 1.00, Bonferroni corrected).

Between-group comparisons showed significantly lower depressive symptom levels in the WG than in the WL at T2 (Δ = −10.31, p = .001).

Model fit indices indicated that fixed effects explained 21.5% of the variance (marginal R² = .215), while the total variance explained including random effects was 74.6% (conditional R² = .746).

#### 3.4.2 Per-Protocol (PP) Sensitivity Analysis

The PP analysis (n = 46), excluding early discontinuations and protocol violations, confirmed the robustness of the findings. The group × time interaction remained significant, F(1, 44.0) = 22.87, p <.001.

The EG showed a marked reduction in depressive symptoms from T1 to T2 (Δ = −12.95, p < .001), whereas no significant change was observed in the WL.

Overall, both the mITT and PP analyses consistently indicated a treatment-specific reduction in depressive symptoms following PEP treatment.

#### 3.4.3 Clinical improvement relative to clinical thresholds

In addition to statistically significant reductions in mean symptom scores, clinically meaningful improvements were observed relative to established severity thresholds (**Figure 3**).

**Figure 3.**
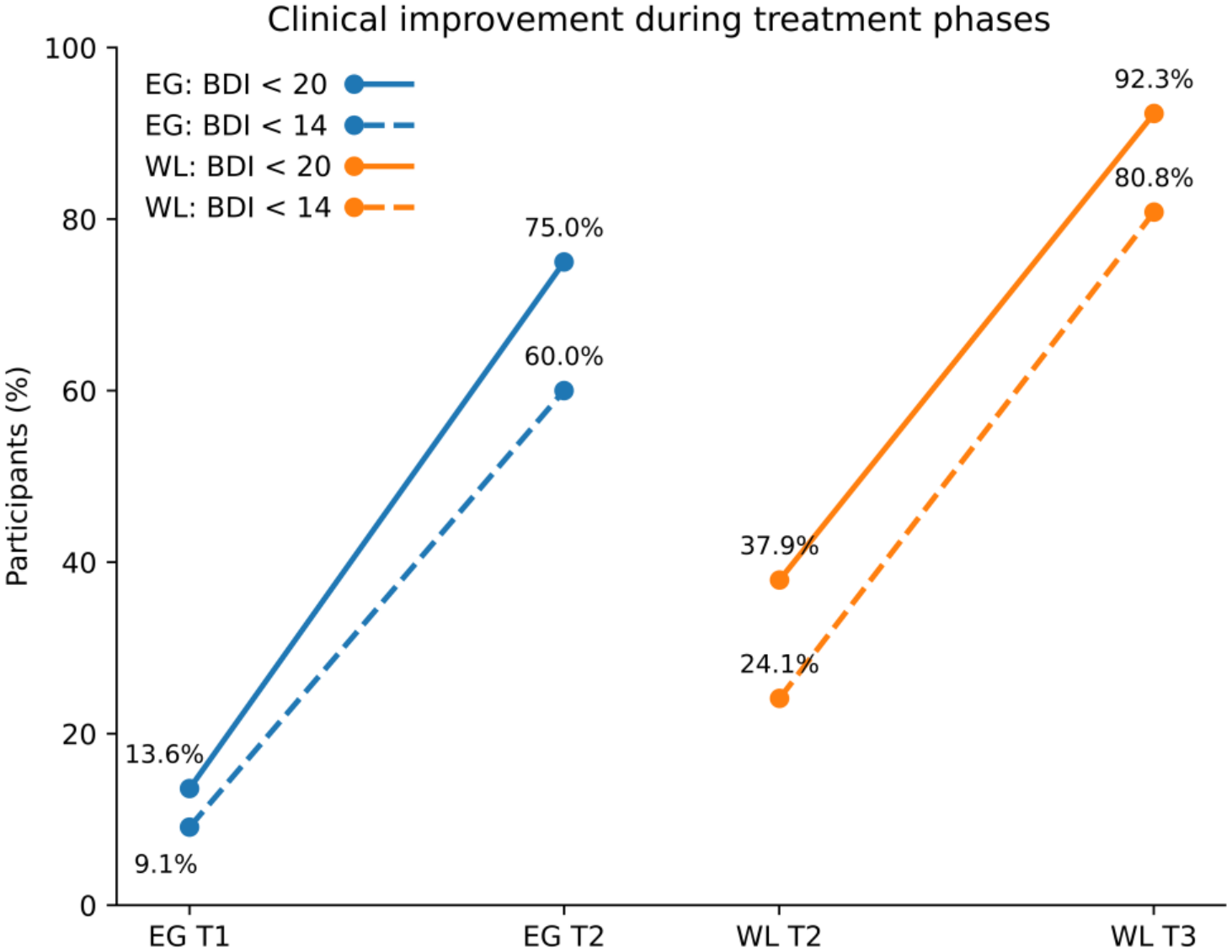
Clinical improvement during treatment phases. Percentage of participants scoring below the threshold for moderate depression (BDI-II < 20) and within the non-clinical range (BDI-II < 14) during the respective treatment phases. For the experimental group, changes from baseline to post-treatment (T1–T2) are shown. For the waitlist group, changes during the delayed intervention phase (T2–T3) are displayed. Percentages are based on participants with available data at each time point.

At baseline, 3 of 22 participants (13.6%) in the EG had BDI-II scores below the threshold for moderate depression (BDI-II < 20). Following treatment, 15 of 20 participants (75.0%) fell below this threshold. In the WL, 11 of 29 participants (37.9%) were below the moderate depression threshold at the end of the waiting period (T2). After receiving the delayed intervention, this proportion increased to 24 of 26 participants (92.3%) at post-treatment (T3).

To further characterize clinically meaningful change, the proportion of participants reaching the non-clinical range (BDI-II < 14) was also examined. In the EG, this proportion increased from 2 of 22 participants (9.1%) at baseline to 12 of 20 participants (60.0%) after treatment and remained at 10 of 17 participants (58.8%) at follow-up. In the WL, the proportion remained largely unchanged during the waiting period (4 of 30 [13.3%] to 7 of 29 [24.1%]) but increased to 21 of 26 participants (80.8%) after the delayed intervention and was 16 of 21 participants (76.2%) at follow-up.

These descriptive proportions are based on participants with available data at each time point. Together, these findings indicate that a substantial proportion of participants not only improved below the threshold for moderate depression but also reached symptom levels within the non-clinical range following the intervention.

#### 3.4.4 Effect size estimates

To facilitate interpretation of the magnitude of treatment effects, standardized effect sizes were calculated. The reduction in depressive symptoms within the EG from baseline to post-treatment corresponded to a very large effect (Cohen’s *d* = 1.71). The between-group difference at post-treatment also reflected a large effect (Cohen’s *d* = 1.11).

In addition, the standardized difference-in-differences effect, reflecting the differential change between the EG and WL from T1 to T2, was large (Cohen’s *d* = 1.23). Together, these estimates indicate a substantial treatment effect of the PEP intervention on depressive symptom severity.

### 3.5 Secondary outcomes (mITT analyses)

Secondary psychological outcomes during the initial study phase (T1–T2) are summarized in **Table 3**.

**Table 3.**
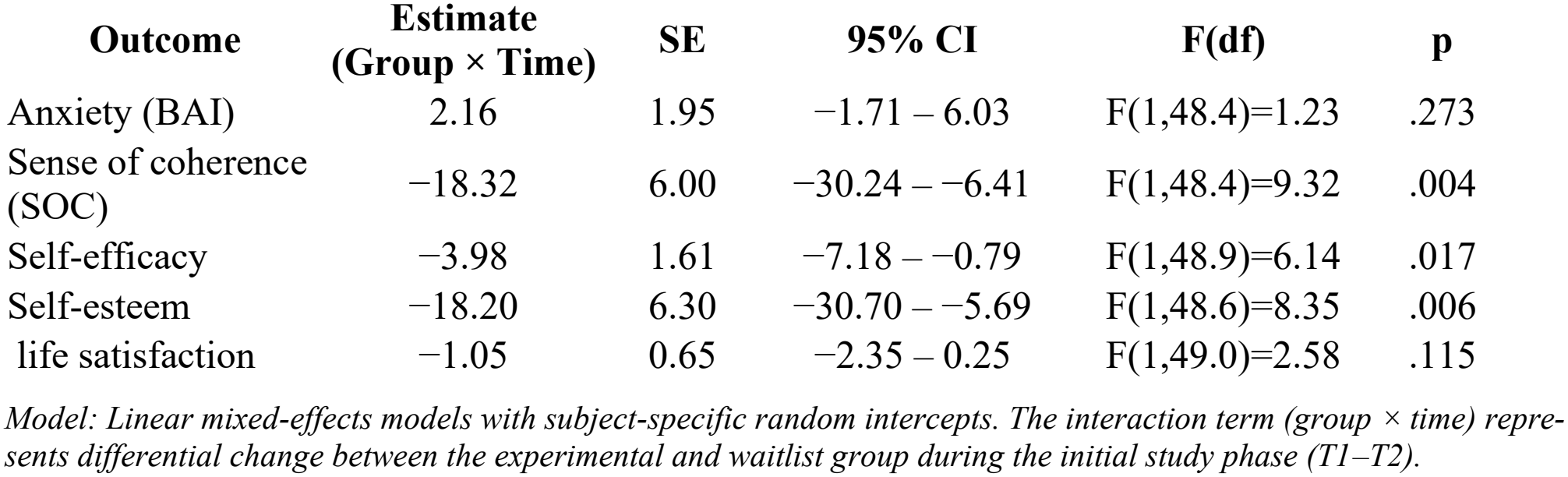
Secondary psychological outcomes during the initial study phase (T1–T2)

| **Outcome** | **Estimate (Group × Time)** | **SE** | **95% CI** | **F(df)** | **p** |
|---|---|---|---|---|---|
| Anxiety (BAI) | 2.16 | 1.95 | −1.71 – 6.03 | F(1,48.4)=1.23 | .273 |
| Sense of coherence (SOC) | −18.32 | 6.00 | −30.24 – −6.41 | F(1,48.4)=9.32 | .004 |
| Self-efficacy | −3.98 | 1.61 | −7.18 – −0.79 | F(1,48.9)=6.14 | .017 |
| Self-esteem | −18.20 | 6.30 | −30.70 – −5.69 | F(1,48.6)=8.35 | .006 |
| life satisfaction | −1.05 | 0.65 | −2.35 – 0.25 | F(1,49.0)=2.58 | .115 |

*Model: Linear mixed-effects models with subject-specific random intercepts. The interaction term (group × time) represents differential change between the experimental and waitlist group during the initial study phase (T1–T2).*

#### 3.5.1 Anxiety (BAI)

Anxiety symptoms showed a significant main effect of time, F(1, 48.4) = 19.48, p < .001, indicating an overall reduction from T1 to T2. The main effect of group was also significant, F(1, 50.6) = 5.86, p = .019, reflecting higher baseline anxiety levels in the WL. However, the group × time interaction was not significant, F(1, 48.4) = 1.23, p = .273. Post hoc comparisons indicated a significant reduction in anxiety in the EG (p = .0045, Bonferroni corrected), whereas changes in the WL were not significant.

#### 3.5.2 Sense of coherence (SOC)

For SOC, the mixed-effects model revealed a significant main effect of time, F(1, 48.4) = 14.53, p <.001, and a significant group × time interaction, F(1, 48.4) = 9.32, p = .004. Post hoc comparisons showed a significant increase in SOC in the EG (Δ = 20.60, p < .001), whereas no significant change occurred in the WL.

#### 3.5.3 life satisfaction

Life satisfaction showed a significant main effect of time, F(1, 49.0) = 11.50, p = .001, indicating increased life satisfaction from T1 to T2 across groups. Neither the main effect of group nor the group × time interaction reached statistical significance (both p > .10).

#### 3.5.4 Self-esteem

Self-esteem showed a significant main effect of time, F(1, 48.6) = 8.54, p = .005, and a significant group × time interaction, F(1, 48.6) = 8.35, p = .006. Post hoc comparisons indicated a significant increase in self-esteem in the EG (Δ = 18.31, p = .0025), whereas no significant change was observed in the WL.

#### 3.5.5 Self-efficacy

Self-efficacy also showed a significant main effect of time, F(1, 48.9) = 6.92, p = .011, and a significant group × time interaction, F(1, 48.9) = 6.14, p = .017. Post hoc comparisons indicated a significant increase in self-efficacy in the EG (p = .0099), while the WL showed no significant change.

#### 3.5.6 Summary of secondary outcomes

Overall, these analyses indicate that the PEP intervention was associated with improvements in several psychological resources, including SOC, self-esteem, and self-efficacy, whereas changes in anxiety and life satisfaction were not significantly different between groups.

#### 3.5.7 Crossover treatment effects in the waitlist group

Within the WL, depressive symptoms showed a significant overall change across assessment points, F(3, 77.5) = 32.3, p < .001. No significant change occurred during the waiting period (T1–T2) (Δ = −1.84, p = .35). After initiation of the PEP intervention, depressive symptoms decreased markedly, with significantly lower scores at post-treatment (T3) compared with baseline (Δ = −16.10, p < .001). Symptom levels remained substantially reduced at six-month follow-up (T4) (Δ = −14.55 vs. baseline, p < .001).

#### 3.5.8 Follow-up stability of treatment effects

Follow-up assessments were conducted six months after treatment completion. Within the EG, a linear mixed-effects model including baseline (T1), post-treatment (T2), and follow-up (T4) revealed a significant effect of time, F(2, 35.0) = 32.5, p < .001. Depressive symptoms decreased substantially from baseline to post-treatment (Δ = −13.4 BDI-II points, p < .001) and remained similarly reduced at follow-up (Δ = −13.7 points vs. baseline, p < .001). There was no significant difference between post-treatment and follow-up, Δ = 0.07, SE = 1.46, t(16.7) = 0.05, p = .961, indicating stable maintenance of treatment gains.

#### 3.5.9 Exploratory analysis: therapist professional background

Because the intervention was delivered by therapists with different levels of formal psychotherapy licensure, an exploratory analysis examined whether treatment effects differed between therapist groups. A linear mixed-effects model including therapist group, time (pre vs. post), and their interaction showed a significant main effect of time, F(1, 45.3) = 80.15, p < .001, indicating substantial symptom reduction across participants. Neither the main effect of therapist group, F(1, 46.6) = 2.67, p = .109, nor the group × time interaction, F(1, 45.3) = 0.01, p = .918, reached statistical significance, suggesting comparable treatment effects across therapist groups. Because therapist groups were not randomly assigned, this analysis should be interpreted cautiously.

This finding suggests that comparable treatment effects in moderate depression may be achievable across practitioner groups with different formal licensure levels.

## 4 Discussion

The present study provides preliminary evidence that a manualized PEP intervention is associated with treatment-specific reductions in depressive symptom severity compared to a waitlist control condition, accompanied by improvements in SOC, self-esteem, and self-efficacy. These effects emerged after twelve sessions and remained stable at six-month follow-up.

### 4.1 Principal findings

Results indicate a treatment-specific reduction in depressive symptom severity following PEP, consistent across mITT and PP analyses and maintained at six-month follow-up. The crossover phase further supported intervention specificity: no symptom changes occurred during the waiting period, whereas marked reductions followed delayed treatment.

Beyond depressive symptoms, the intervention was associated with significant increases in SOC, self-esteem, and self-efficacy, while no differential treatment effects were observed for anxiety or life satisfaction. Exploratory analyses further suggested comparable effects across practitioner groups with different levels of formal psychotherapy licensure.

### 4.2 Interpretation of effects

The observed reduction in depressive symptom severity is consistent with the core theoretical rationale of PEP. By simultaneously engaging top-down cognitive processes and bottom-up regulatory pathways (cf. Gross, 2015), PEP aims to address all components of affective distress rather than targeting cognition or arousal in isolation. The deliberate in-session elicitation of core depressive symptoms, combined with real-time regulation through sensorimotor self-stimulation, may facilitate corrective affective experiences considered central to lasting symptom change (Foa and Kozak, 1986). The structured identification and restructuring of dysfunctional self-concepts, consolidated through simultaneous acupoint tapping, provides a mechanism by which maladaptive depressive schemas may be durably modified.

The significant improvements in self-esteem and self-efficacy are particularly coherent with this framework. PEP incorporates structured self-esteem training as an explicit component and directly targets unconscious self-critical patterns through its standardized procedures. The relational context - characterized by ease, confidence, and gently attuned humor - may further support consolidation of a more adaptive self-referential stance, consistent with evidence linking these therapeutic qualities to increases in optimism, resilience, and positive affect (Siviy and Panksepp, 2011; Proyer et al., 2021; Shen and Crawley, 2025). The significant increase in SOC is similarly interpretable: as dysfunctional self-concepts are restructured, the world may come to be experienced as more comprehensible, manageable, and meaningful. Given that SOC has been proposed as both a resilience resource and a mediator of long-term mental health (Eriksson and Lindström, 2006), its enhancement may contribute to the observed stability of treatment gains at follow-up.

The absence of a differential treatment effect for anxiety may partly reflect comparatively low baseline anxiety levels in the sample (median BAI = 15.5, marginally below the clinical cut-off of 16), which may have reduced sensitivity for between-group detection. Post hoc analyses nonetheless revealed a significant within-group reduction in the experimental condition. The null finding for life satisfaction warrants similar consideration in future work.

The crossover phase constitutes an internal replication of the treatment effect. This pattern, together with a substantial proportion of participants moving below the moderate depression threshold and the persistence of improvements at six-month follow-up, strengthens confidence that the observed effects are attributable to the intervention rather than spontaneous remission or nonspecific time effects.

### 4.3 Potential underlying mechanisms of PEP

Contemporary models increasingly describe MDD not solely as a mood disorder, but as a condition characterized by alterations across multiple neurophysiological systems (Slavich and Irwin, 2014). Within a biopsychosocial framework, genetic vulnerability, early life adversity, social stressors, and maladaptive cognitive schemas converge to produce chronic allostatic load (Engel, 1977; Slavich, 2020), manifesting in reduced parasympathetic activity, diminished autonomic flexibility, and altered inflammatory signaling (Kuzminskaite et al., 2021; De Koning et al., 2022). Interventions that target cognitive schemas alongside physiological processes - as PEP does - may therefore represent a theoretically coherent therapeutic approach.

SOC, self-efficacy, self-esteem, and life satisfaction were selected as key variables because they are closely linked to life satisfaction and have been implicated in the development, maintenance, and coping-related buffering of depressive symptoms (Antonovsky, 1987; Flannery and Flannery, 1990; Bandura, 1997; Maciejewski et al., 2000; Dezutter et al., 2013; Orth and Robins, 2013; Sowislo and Orth, 2013; Wang et al., 2022). Beyond their relevance as associated outcomes, these constructs may also represent mechanisms of change, as several PEP elements explicitly target internal psychological resources through tapping, self-affirmation, and related cognitive-emotional techniques (Grabener et al., 2026; Bohne, 2021, 2024).

The observed increases in these constructs are clinically meaningful. SOC reflects a global orientation of comprehensibility, manageability, and meaningfulness that buffers psychological distress and supports adaptive coping (Antonovsky, 1987; Schäfer et al., 2022). Low self-esteem is a central feature of depressive pathology and a well-established predictor of symptom persistence and relapse (Orth and Robins, 2013; Sowislo and Orth, 2013). Self-efficacy reflects beliefs in one’s capacity to cope with challenges and has repeatedly been associated with resilience and lower vulnerability to depressive symptomatology (Bandura, 1997; Maciejewski et al., 2000). Taken together, these changes suggest that the intervention may have affected underlying resilience-related and self-referential processes rather than merely reducing symptoms.

The observed increase in self-efficacy may be interpreted through Bandura’s (1997) five sources of self-efficacy (Grabener et al., 2026). Repeated successful application of tapping sequences to regulate distress may contribute mastery experiences; therapist co-tapping may function as vicarious experience modelling effective coping; self-affirming statements and cognitive reframing may act as verbal persuasion; and the combination of focused attention, bilateral sensorimotor self-stimulation, and emotional activation may influence the physiological and affective states that shape perceived capability.

PEP further combines structured cognitive interventions with sensorimotor self-stimulation - tapping, guided eye movements, prolonged exhalation, and vocalization - which may engage bottom-up emotion regulation and influence autonomic functioning, although this mechanism remains to be empirically established. Evidence from tapping-based intervention studies shows significant within-session cortisol reductions compared to cognitive or supportive conversational approaches (Church et al., 2012b; Stapleton et al., 2020), a finding particularly relevant given that elevated pre-treatment cortisol has been associated with poorer outcomes in depression (Fischer et al., 2017).

A potential mechanism for these cortisol-related effects may involve self-stimulation of the trigeminal nerve through tapping on facial skin areas. TNS has been explored as a therapeutic approach for several disorders (Powell et al., 2023), including depression, with promising early effect sizes (Cook et al., 2013, 2016), and has been proposed to influence affective and stress-related processes through downstream effects on inflammatory pathways and social-affective functioning (Miller and Raison, 2016; Austelle et al., 2022).

A further mechanism may involve the circular rubbing below the collarbone characteristic of PEP. Self-touch has been reconceptualized as a pathway of emotion regulation acting through neurophysiological and social-affective processes (Ugurlu and Keltner, 2026) and has been associated with oxytocin release (Von Au et al., 2025) and cortisol reduction (Dreisoerner et al., 2021).

### 4.4 Clinical Implications

A substantial proportion of patients with depressive symptoms are initially treated in primary care by general practitioners, physicians without formal psychotherapy specialization, or non-medical practitioners. International recommendations increasingly emphasize the integration of brief psychological interventions into primary care to reduce treatment gaps (Cobos-Campos et al., 2025). The present findings suggest that a structured, manualized intervention such as PEP may be feasible across different practitioner backgrounds and therefore suitable for dissemination beyond specialized psychotherapy settings.

This interpretation is supported by the non-significant therapist licensure × time interaction in exploratory analyses, indicating that treatment outcomes were comparable across practitioner backgrounds and that the intervention can be delivered consistently in heterogeneous care contexts.

The twelve-session format also suggests time efficiency relative to naturalistic outpatient psychotherapy. The multicentre Coordination of Data Acquisition at Research Clinics for Psychotherapy (KODAP) study, conducted across 29 university outpatient clinics, reported pre–post effect sizes of approximately d ≈ 0.95 overall and up to d ≈ 1.25 in depressed patients following an average of around 40 sessions (Velten et al., 2025), whereas comparable symptom reductions appear achievable in the present study in a substantially shorter treatment period. Given well-documented delays in access to psychotherapy, such efficiency may represent a clinically and systemically meaningful advantage - though this comparison should be interpreted with caution given the pilot design and smaller sample.

### 4.5 Methodological Limitations & Implications for Future Research

Several limitations should be considered. Group allocation was only partially randomized: participants frequently registered in specific cities where only a single therapist was available, precluding full randomization. This pragmatic constraint limits internal validity, and future research should implement fully randomized controlled trials.

The crossover design was not fully symmetric, as the WL had one additional measurement occasion. Future studies should implement balanced assessment schedules to allow more rigorous examination of crossover effects.

The sample included 22 participants in the EG and 30 in the WL. Although modest, this already exceeds many previously published studies on tapping-based interventions (Church et al., 2012a; Chatwin et al., 2016). Sex distribution differed between groups, with a higher proportion of female participants in the waitlist condition; however, sensitivity analyses including sex as a fixed effect did not materially alter the group × time interaction.

Depressive symptom severity was assessed using the BDI-II supplemented by a brief clinical telephone conversation rather than structured diagnostic interviews, limiting diagnostic accuracy. Treatment fidelity was not formally assessed. Outcomes relied exclusively on self-report, which may be susceptible to response bias. Future research would benefit from structured clinical interviews, fidelity assessment, and clinician-rated or objective outcome measures.

The intentional inclusion of practitioners with heterogeneous professional backgrounds provides ecological validity but also introduces variability in therapeutic experience that may have influenced outcomes. Future studies should examine therapist-related factors more systematically.

Finally, the multicomponent nature of PEP precludes conclusions about the relative contribution of individual elements. Dismantling designs or component analyses in future research could clarify the mechanisms underlying treatment effects.

### 4.6 Conclusions

The present study provides initial evidence that PEP is associated with meaningful reductions in depressive symptom severity and improvements in SOC, self-esteem, and self-efficacy within a brief twelve-session format, with effects maintained at six-month follow-up. The crossover design offered an internal replication of these findings, and exploratory analyses suggested that outcomes were not contingent on formal psychotherapy licensure, pointing toward potential scalability across diverse care settings. While the preliminary nature of this pilot trial and its methodological constraints require cautious interpretation, the magnitude and consistency of the observed effects support the clinical relevance of PEP as a brief intervention for moderate depressive episodes. Larger randomized controlled trials with standardized diagnostic procedures, formal fidelity assessment, and objective outcome measures are needed to establish efficacy and to clarify the active mechanisms underlying treatment response.

## 6 Author Contributions

AP, LG, BJ, CK, MB, and FB contributed to the conceptualization and design of the study. AP, LG, BJ, CK, and MB contributed to the methodology and development of the treatment manual, with MB leading its development based on the method he originally developed. AP, LG, SJ, and AR were responsible for data collection and study implementation. FB performed the statistical analyses. AP, LG, CK, BJ, and FB drafted the manuscript. LG, FB, and MB critically revised the manuscript for important intellectual content. All authors contributed to the interpretation of the data, reviewed the manuscript, and approved the submitted version. AP and LG contributed equally to this work and share first authorship.

## 8 Generative AI Statement

The author(s) declare that Generative AI was used in the creation of this manuscript. ChatGPT (OpenAI; various models, accessed August 2024 to February 2026) was used to support the development of custom Python analysis scripts and for language editing and structural refinement of the manuscript. All AI-assisted code and text were reviewed and verified by the authors, who take full responsibility for the content.

## 9 Data Availability Statement

The dataset generated for this study can be found on zenodo (DOI: 10.5281/zenodo.3950188).

https://zenodo.org/records/3950188

